# Fit-for-Purpose Qualification of an Eight-Color Flow Cytometry Assay for Simultaneous Quantification of PD-1 and Polyfunctional Intracellular Cytokines (IL-2, IFN-γ, TNF-α) in Human PBMC

**DOI:** 10.64898/2026.12.01.26369454

**Authors:** Jiaona Guang, Min Tang, Ming Ni, Ziwei Zhang, Lijie Jiang, Hongjuan Wang, Kaitong Li

## Abstract

**Background:** Simultaneous quantification of programmed cell death protein 1 (PD-1, CD279) and intracellular effector cytokines (IL-2, IFN-γ, TNF-α) in human peripheral blood mononuclear cells (PBMC) supports pharmacodynamic and cellular immunogenicity monitoring in immuno-oncology and vaccine trials, yet formal GLP-aligned qualification datasets remain scarce.

**Methods:** An eight-color flow cytometry panel (FVS780, CD3, CD4, CD8, PD-1, IL-2, IFN-γ, TNF-α) incorporating dual-stage PD-1 staining and post-permeabilization lineage staining was qualified under GLP-aligned principles on a DxFLEX cytometer across three healthy donors, three replicates, three runs, and two analysts. Specificity (PMA+Ionomycin vs. DMSO), intra- and inter-assay precision, and 25 h post-staining stability (2–8 °C, dark) were assessed across five modules encompassing 71 readouts (40 protocol-designated primary populations, typically >5%; 31 low-abundance ≤5% subsets).

**Results:** Negative-control backgrounds remained 0.00–0.08% across Runs 1–3 (n = 54) and including 25 h (n = 72; limit ≤5%). Stimulated responses yielded absolute differences (Δ) of 8.16–68.52% and positive-to-negative ratios of 351.7–11,095.3-fold (criteria ≥3-fold and Δ ≥0.05%). All 40 primary readouts satisfied precision criteria (intra-assay CV 0.19–14.99%; inter-assay CV ≤30% in 3/3 donors for 35/40 and 2/3 donors for 5/40 readouts) and 25 h stability (CV 0.65–17.03%, 3/3 donors; C0 vs. 25 h r = 0.9964, R^2^ = 0.9928).

**Conclusions:** This eight-color PD-1 and polyfunctional ICS assay exhibits robust specificity, multi-analyst precision, and 25 h post-staining stability, providing a fit-for-purpose clinical cytometry framework for regulated cellular immunomonitoring.

## 1. Introduction

Cellular immune monitoring has become an indispensable pharmacodynamic and immunogenicity endpoint in clinical trials of immune checkpoint inhibitors, therapeutic cancer vaccines, prophylactic vaccines, and cell or gene therapies [1–3]. Unlike humoral assays that quantify circulating antibodies, functional T-cell assays directly characterize the frequency, lineage identity, cytokine secretion profile, and immunoregulatory state of responding lymphocytes. Regulatory guidance from the U.S. Food and Drug Administration (FDA), European Medicines Agency (EMA), World Health Organization (WHO), and China’s National Medical Products Administration (NMPA) emphasizes characterizing functional T-cell responses during the clinical development of vaccines and active cancer immunotherapies [4–6].

Programmed cell death protein 1 (PD-1, CD279) is a central co-inhibitory receptor governing T-cell activation, peripheral tolerance, and functional exhaustion under chronic antigen exposure or within the tumor microenvironment [7]. In clinical trials evaluating PD-1/PD-L1 blockade, combination immunotherapies, or personalized neoantigen vaccines, simultaneously measuring PD-1 expression alongside intracellular effector cytokines (IL-2, IFN-γ, and TNF-α) within the same T-cell subsets captures both checkpoint modulation and effector polyfunctionality [2,7,8]. Polyfunctional T cells co-expressing two or three cytokines (e.g., IL-2+TNF-α+IFN-γ+) are consistently associated with enhanced proliferative capacity, superior effector quality, and improved clinical outcomes compared with single-cytokine secretors [8–10]. Integrating PD-1 into a single-tube multicolor intracellular cytokine staining (ICS) panel therefore yields single-cell phenotypic and functional resolution that neither bulk cytokine immunoassays nor single-analyte ELISpot can provide.

Translating multicolor ICS into regulated clinical cytometry nonetheless presents substantial methodological challenges. Because viable human lymphocytes lack certified reference materials and exhibit inherent biological and pre-analytical variability, flow cytometry assays are quasi-quantitative and require fit-for-purpose qualification or validation aligned to their intended context of use [11,12]. Consensus standards—including CLSI guideline H62, updated flow cytometry method validation protocols (Selliah et al.), and clinical bioanalysis white papers—prioritize instrument quality control, system suitability, specificity, within-run repeatability, multi-analyst/multi-run intermediate precision, and post-staining stability [11–14]. Moreover, minimal reporting frameworks such as MIFlowCyt and MIATA recommend full disclosure of antibody clones, fluorochrome-to-detector assignments, staining sequences, representative gating hierarchies, and target acquisition event counts to support reproducibility and cross-laboratory transfer [15,16].

Although landmark ICS qualification studies have established performance benchmarks in human and non-human primate vaccine settings [8–10,17,18], published GLP-aligned qualification datasets that simultaneously quantify PD-1 and multi-cytokine combinatorial polyfunctionality in cryopreserved human PBMC—while empirically characterizing precision across both primary and low-abundance (≤5%) subsets and verifying ≥24 h post-staining stability—remain limited.

Importantly, this work forms part of a complementary cellular immunomonitoring platform suite developed at our facility. We previously reported a full GLP-aligned bioanalytical validation of a direct ex vivo three-cytokine human PBMC ELISpot panel (IFN-γ, IL-2, IL-4) covering sensitivity (LOD/LLOQ), precision, linearity, robustness, and pre-analytical blood/PBMC stability [19], and separately characterized an in vitro stimulation (IVS) sensitization workflow for detecting ultra-low-frequency antigen-specific T-cell responses [20]. Whereas ELISpot excels in high-throughput spot enumeration without single-cell phenotyping and IVS requires 10–14 days of ex vivo expansion, the direct ex vivo eight-color flow cytometry method qualified here resolves surface/intracellular PD-1 co-expression and three-cytokine polyfunctionality in a single analytical tube without prolonged culture.

In this study, we conducted a fit-for-purpose, GLP-aligned qualification of an eight-color flow cytometry method for simultaneous quantification of PD-1, IL-2, IFN-γ, and TNF-α in cryopreserved human PBMC. Across five hierarchical gating modules encompassing 71 distinct cellular readouts (40 protocol-designated primary evaluated populations and 31 low-abundance subsets), we systematically assessed system suitability, specificity, multi-analyst intra- and inter-assay precision, the empirical precision–abundance boundary, and 25 h post-staining stability at 2–8 °C protected from light.

## 2. Materials and Methods

### 2.1 Quality system, study design, and human PBMC specimens

This method qualification was performed at JOINN Medical Testing Laboratories (Beijing) Co., Ltd. under a quality system aligned with U.S. FDA Good Laboratory Practice (21 CFR Part 58), China NMPA Good Laboratory Practice for Non-Clinical Laboratory Studies (Order No. 34, September 2017), and the CFDI/NMPA Guideline for the Management of Bioanalytical Laboratories for Drug Clinical Trials (September 2025) [21,22]. All activities followed an approved qualification protocol, formal amendment, and institutional standard operating procedures (SOPs). Independent Quality Assurance Unit (QAU) audits covered the protocol, experimental execution, raw analytical data, and final summary report; no protocol deviations occurred.

Cryopreserved human PBMC from three healthy adult donors were procured from a commercial biospecimen supplier (TPCS) and stored in liquid nitrogen until use. Donors were assigned anonymized identifiers (Donor 1, Donor 2, and Donor 3); no prospective human subject recruitment, clinical intervention, or access to personally identifiable donor information was involved.

The qualification design comprised three independent analytical runs executed by two analysts over two calendar days (with independent review and data verification), testing three donors in triplicate per run (3 × 3 × 3 = 27 determinations per readout for precision and specificity). Post-staining stability (25 h at 2–8 °C protected from light) was evaluated in Run 1 across all three donors (Figure 1A).

**Figure 1.**
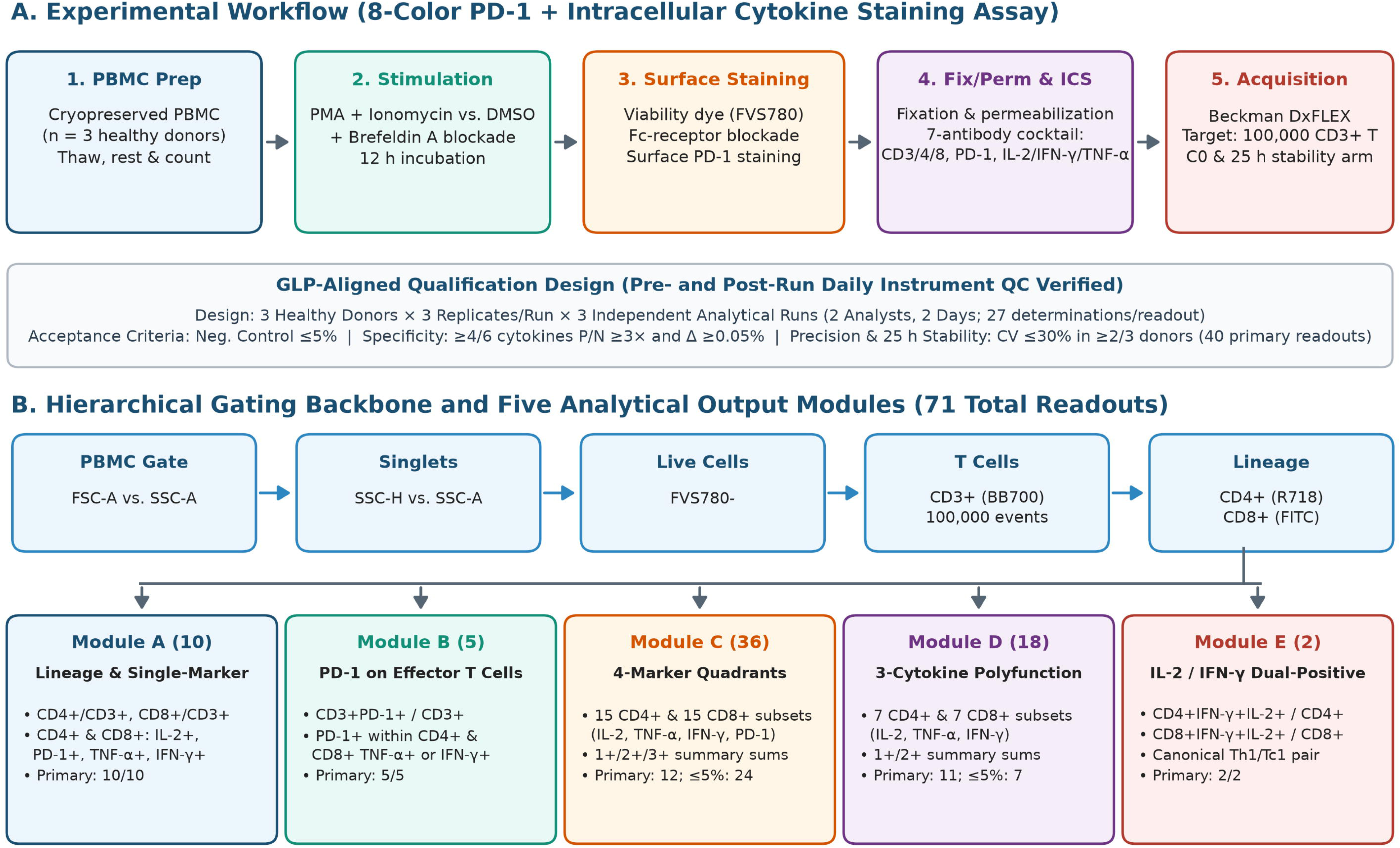
Experimental workflow and five-module analytical architecture for the eight-color PD-1 and intracellular cytokine staining (ICS) assay. **(A)** End-to-end sample processing workflow from cryopreserved human PBMC thawing and 2 h resting through 12 h PMA+Ionomycin (or DMSO negative control) stimulation with Brefeldin A blockade, FVS780 viability staining, Fc-receptor blockade, pre-fixation surface PD-1 (BV421, clone MIH4) staining, fixation/permeabilization, post-permeabilization seven-antibody cocktail staining (including second-stage PD-1), and Beckman Coulter DxFLEX acquisition (target 100,000 CD3+ events; immediate C0 and 25 h 2–8 °C dark stability arms), with GLP-aligned qualification design and prespecified acceptance criteria summarized below. **(B)** Shared hierarchical gating backbone (PBMC [FSC-A vs. SSC-A] → singlets [SSC-H vs. SSC-A] → live FVS780− → CD3+ T cells → CD4+/CD8+ T cells) feeding into five analytical output modules (Modules A–E) comprising 71 total cellular readouts (40 protocol-designated primary evaluated readouts [typically >5% of parent] and 31 low-abundance ≤5% subsets).

### 2.2 Reagents and eight-color antibody panel

Thawing, washing, and cell culture used CTL-Wash™ and CTL-TEST™ media (Cellular Technology Limited, CTL). Viability discrimination used Fixable Viability Stain 780 (FVS780; BD Biosciences; 1:999 dilution). Polyclonal positive stimulation used Cell Activation Cocktail without Brefeldin A (PMA + Ionomycin; 1:1000 dilution), and unstimulated negative controls used DMSO (1:400 dilution). Intracellular cytokine retention used Protein Transport Inhibitor containing Brefeldin A (GolgiPlug™; BD Biosciences; 1:200 dilution). Fc-receptor blockade used Human TruStain FcX™ (BioLegend), and fixation/permeabilization used the BD Cytofix/Cytoperm™ kit and 1× Perm/Wash™ buffer.

The eight-color antibody panel (seven BD Biosciences fluorochrome-conjugated monoclonal antibodies plus FVS780 viability dye), including verified antibody clones, catalog numbers, staining stages, and Beckman Coulter DxFLEX optical detector channels in compliance with MIFlowCyt [15], is detailed in Table 1. Reagent catalog numbers were locked by protocol without restricting to single reagent lots.

**Table 1.** Eight-color flow cytometry antibody panel and DxFLEX detector configuration (MIFlowCyt summary).

| **Target Marker** | **Fluorochrome** | **DxFLEX Channel** | **Clone** | **Species / Isotype** | **Manufacturer** | **Catalog No.** | **Volume / Test (µL)** | **Staining Stage** |
|---|---|---|---|---|---|---|---|---|
| Viability | FVS780 | APC-A750-A | — | Amine-reactive dye | BD Biosciences | —* | 100 (1:999 dil.) | Pre-fixation (live cells) |
| CD279 (PD-1) | BV421 | PB450-A | MIH4 | Mouse IgG1, κ | BD Biosciences | 564323 | 2.5 + 2.5 | Dual-stage: pre-fixation surface + post-perm cocktail** |
| CD3 | BB700 | PC5.5-A | OKT3 | Mouse IgG2a, κ | BD Biosciences | 566818 | 2.5 | Post-perm cocktail |
| CD4 | R718 | APC-A700-A | SK3 | Mouse IgG1, κ | BD Biosciences | 566930 | 2.5 | Post-perm cocktail |
| CD8 | FITC | FITC-A | RPA-T8 | Mouse IgG1, κ | BD Biosciences | 555366 | 10.0 | Post-perm cocktail |
| IFN-γ | BV510 | KO525-A | B27 | Mouse IgG1, κ | BD Biosciences | 563287 | 2.5 | Post-perm cocktail |
| TNF-α | PE | PE-A | MAb11 | Mouse IgG1, κ | BD Biosciences | 559321 | 10.0 | Post-perm cocktail |
| IL-2 | APC | APC-A | MQ1-17H12 | Rat IgG2a, κ | BD Biosciences | 554567 | 2.5 | Post-perm cocktail |

*\*Catalog numbers for FVS780 and ancillary stimulation/blocking kits are maintained in facility SOPs.*
*\*\*Per protocol, BV421 anti-CD279 (PD-1) was added both prior to fixation for native surface epitope staining and within the post-permeabilization seven-antibody cocktail to capture any internalized/intracellular PD-1 following 12 h PMA+Ionomycin activation.*

### 2.3 PBMC thawing, resting, stimulation, and dual-stage staining workflow

Cryopreserved PBMC vials were rapidly thawed at 37 °C, washed with CTL-Wash™ medium, resuspended in CTL-TEST™ medium, and rested for 2 h at 37 °C with 5% CO□. Following fluorescence viability counting on a CTL S6 Universal Analyzer, cells were seeded into 96-well U-bottom plates (∼1 × 10□ cells/well) and stimulated for 12 h at 37 °C with 5% CO□ using PMA+Ionomycin (1:1000) or DMSO negative control (1:400) in the presence of Brefeldin A (GolgiPlug™, 1:200).

After stimulation and washing, cells underwent sequential room-temperature dark incubations for FVS780 viability staining (1:999), Human TruStain FcX™ blockade, and pre-fixation surface staining with BV421 anti-human CD279 (PD-1, clone MIH4). Cells were then fixed and permeabilized using BD Cytofix/Cytoperm™ at 2–8 °C protected from light, washed with 1× Perm/Wash™ buffer, and stained at room temperature in the dark with a freshly prepared seven-antibody cocktail containing CD3-BB700, CD4-R718, CD8-FITC, second-stage PD-1-BV421, IFN-γ-BV510, TNF-α-PE, and IL-2-APC (Table 1).

Post-permeabilization staining of CD3, CD4, and CD8 is a validated ICS strategy that prevents underestimation of CD4+ T cells caused by PMA-induced surface CD4 internalization [8,10], while dual-stage PD-1 staining ensures robust detection of both native surface and internalized PD-1. Following final washes, stained cells were resuspended and acquired on a Beckman Coulter DxFLEX flow cytometer (CytExpert for DxFLEX v2.0.0.283).

### 2.4 Hierarchical gating strategy and five analytical output modules

Detector voltages were locked in the acquisition method template, while fluorescence compensation was adjusted as needed for donor-specific optical differences. Daily instrument QC was performed both before and after each analytical run; only runs passing both pre-run and post-run QC were accepted.

All data were analyzed using a standardized hierarchical gating backbone illustrated schematically in Figure 1B and demonstrated on representative stimulated DxFLEX data in Figure 2A: (1) PBMC gated on FSC-A vs. SSC-A; (2) single cells (Singlets) gated on SSC-H vs. SSC-A to exclude aggregates; (3) viable cells (Live) gated as FVS780− (APC-A750-A vs. SSC-A); (4) T cells gated as CD3+ (PC5.5-A vs. SSC-A, targeting 100,000 CD3+ events or full-well acquisition if fewer events were available); and (5) helper and cytotoxic T-cell lineages resolved as CD4+ (APC-A700-A) and CD8+ (FITC-A). From this backbone, five hierarchical analytical modules encompassing 71 total readouts were quantified:

- Module A — T-cell lineage and single-marker expression (10 readouts; Figure 2B): CD4+/CD3+, CD8+/CD3+, and single-positive frequencies of IL-2+, PD-1+, TNF-α+, and IFN-γ+ within CD4+ and CD8+ T cells.
- Module B — PD-1 expression on total T cells and effector cytokine-positive subsets (5 readouts; Figure 2C): CD3+PD-1+/CD3+ plus PD-1+ percentages gated within CD4+IFN-γ+, CD4+TNF-α+, CD8+IFN-γ+, and CD8+TNF-α+ populations.
- Module C — Four-marker (IL-2, TNF-α, IFN-γ, PD-1) sequential quadrant combinations and polyfunctionality (36 readouts; Supplementary Figure S1): Within both CD4+ and CD8+ T cells, a two-tier sequential quadrant hierarchy first partitioned cells on TNF-α PE-A vs. IL-2 APC-A into four parent quadrants (IL-2+TNF-α+, IL-2+TNF-α−, IL-2−TNF-α+, IL-2−TNF-α−), each subsequently partitioned on PD-1 PB450-A vs. IFN-γ KO525-A into four child quadrants, yielding all 15 non-empty four-marker combinations per lineage (30 subsets) plus aggregate single-, double-, and triple-positive summary frequencies (6 summaries).
- Module D — Three-cytokine (IL-2, TNF-α, IFN-γ) combinations and polyfunctionality (18 readouts): All 7 non-empty three-cytokine combinations within CD4+ and CD8+ T cells (14 subsets) plus aggregate single- and double-positive summary frequencies (4 summaries).
- Module E — Canonical dual IFN-γ+IL-2+ co-expression (2 readouts): CD4+IFN-γ+IL-2+/CD4+ and CD8+IFN-γ+IL-2+/CD8+.

**Figure 2.**
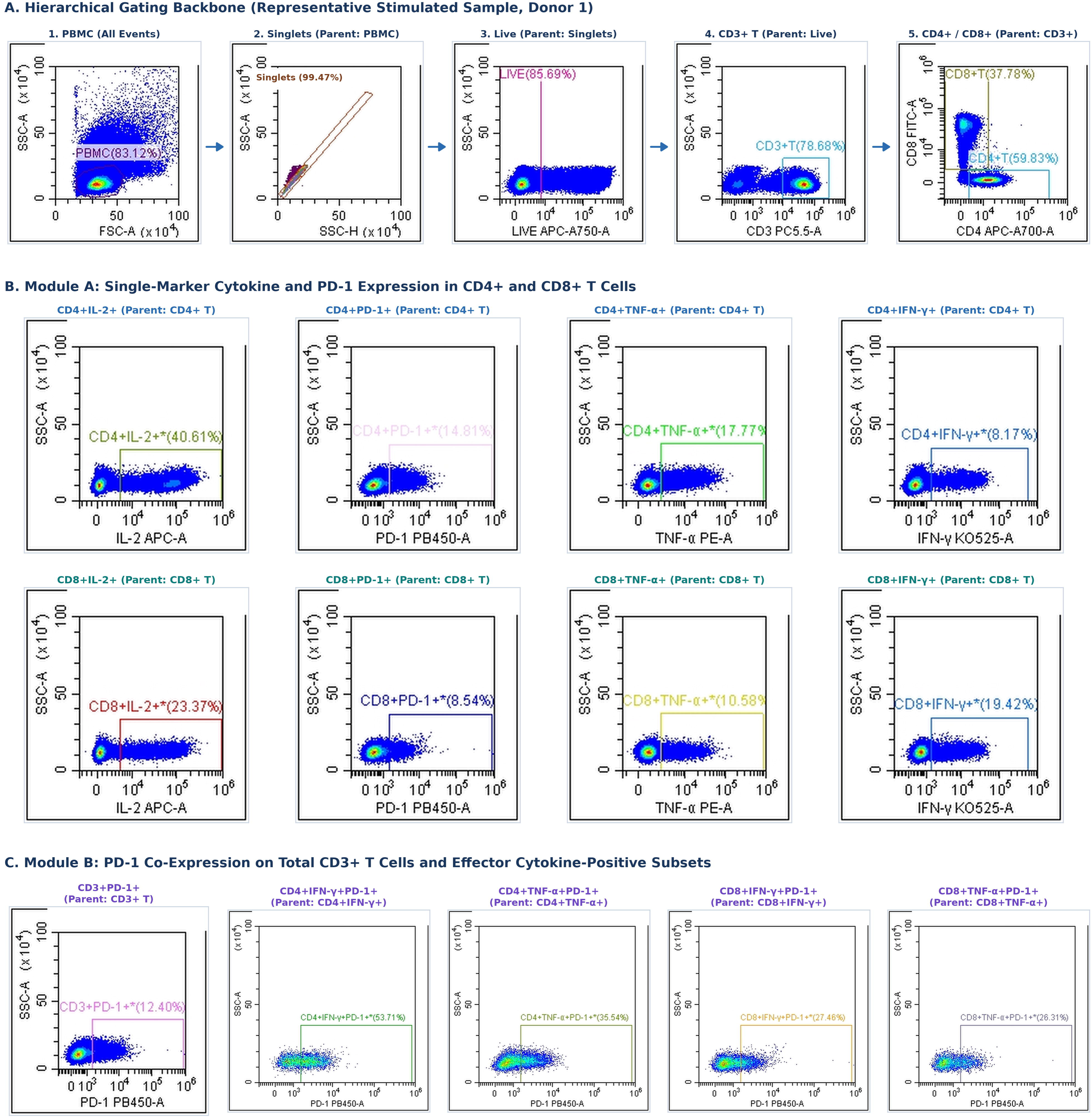
Representative Beckman Coulter DxFLEX flow cytometry gating strategy across the lineage backbone, Module A, and Module B. Representative PMA+Ionomycin-stimulated PBMC plots (Donor 1) illustrating: **(A)** the five-step hierarchical gating backbone (PBMC [83.12%] → Singlets on SSC-H vs. SSC-A [99.47%] → Live FVS780− on APC-A750-A [85.69%] → CD3+ T cells on PC5.5-A [78.68%] → CD4+ [APC-A700-A, 59.83%] and CD8+ [FITC-A, 37.78%] T cells); **(B)** Module A single-marker expression of IL-2+ (APC-A), PD-1+ (PB450-A), TNF-α+ (PE-A), and IFN-γ+ (KO525-A) within CD4+ (upper row) and CD8+ (lower row) T cells; and **(C)** Module B PD-1+ gating within total CD3+ T cells and effector cytokine-positive (CD4+IFN-γ+, CD4+TNF-α+, CD8+IFN-γ+, and CD8+TNF-α+) subsets. Complete two-tier sequential quadrant plots for Module C are presented in Supplementary Figure S1.

### 2.5 Qualification parameters, acceptance criteria, and statistical analysis

Acceptance criteria were prespecified per protocol referencing CLSI H62 and Selliah et al. [11,12]:

1. System suitability: Daily pre-run and post-run instrument QC passed; unstimulated negative-control (DMSO) intracellular cytokine frequencies (IL-2+, TNF-α+, IFN-γ+ within CD4+ and CD8+ T cells) ≤5%.
2. Specificity: Evaluated across three donors × three replicates × three runs. Among the six stimulated cytokine readouts (CD4+ and CD8+ IL-2+, TNF-α+, IFN-γ+), at least four must achieve both a positive-to-negative ratio (P/N) ≥3-fold and an absolute difference (Δ = Positive − Negative) ≥0.05%. When a negative-control value equaled 0.00%, P/N was reported as not applicable (NA) and specificity was evaluated directly by Δ.
3. Precision (intra-assay and inter-assay): Evaluated across three donors × three replicates × three independent runs (two analysts, two days). Intra-assay %CV was calculated as sample SD/mean (×100%) across three within-run replicates (n = 3, yielding 9 donor-run evaluations per readout). Inter-assay (total intermediate) %CV was calculated across all nine pooled replicate measurements per donor across the three runs (n = 9). Acceptance required intra- and inter-assay %CV ≤30% in ≥2/3 donors for the 40 protocol-designated primary evaluated populations (typically >5% of parent). The 31 low-abundance (≤5%) combinatorial subsets were exempt from formal acceptance criteria per protocol and were retained transparently to map empirical imprecision versus abundance.
4. Post-staining stability (25 h): Stained triplicate wells from all three donors in Run 1 were acquired immediately after staining (C0) and again after 25 h storage at 2–8 °C protected from light. Stability %CV was calculated across combined C0 and 25 h replicate measurements per donor (n = 6 for Donors 1 and 3; n = 5 for Donor 2, in which two 25 h replicates were acquired). Acceptance required %CV ≤30% in ≥2/3 donors across the 40 primary evaluated populations.

Primary qualification statistics were calculated in Microsoft Excel (rounded to two decimal places) per institutional SOP and independently verified by Python script without altering reported qualification CV values. Linear regression and Pearson concordance (r, R^2^) comparing C0 and 25 h donor means across all 71 readouts (n = 213 pairs) and publication figures were generated in Python (matplotlib / numpy).

## 3. Results

### 3.1 System suitability, representative gating, and specificity

All pre-run and post-run DxFLEX instrument QC checks passed across all three analytical runs. Representative stimulated dot plots (Figure 2 and Supplementary Figure S1) confirmed clear visual resolution of PBMC, Singlets (SSC-H vs. SSC-A, 99.47%), Live (FVS780−, 85.69%), CD3+ (78.68%), CD4+ (59.83%), and CD8+ (37.78%) gates, as well as distinct cytokine-positive and PD-1+ populations across Modules A–C.

In unstimulated negative-control (DMSO) wells across Runs 1–3 (n = 54) as well as including the 25 h stability time point (n = 72 individual cytokine measurements across CD4+ and CD8+ IL-2+, TNF-α+, and IFN-γ+), background cytokine frequencies remained between 0.00% and 0.08%, well below the ≤5% system suitability threshold (Figure 3A; Table 2; Supplementary Table S2).

**Figure 3.**
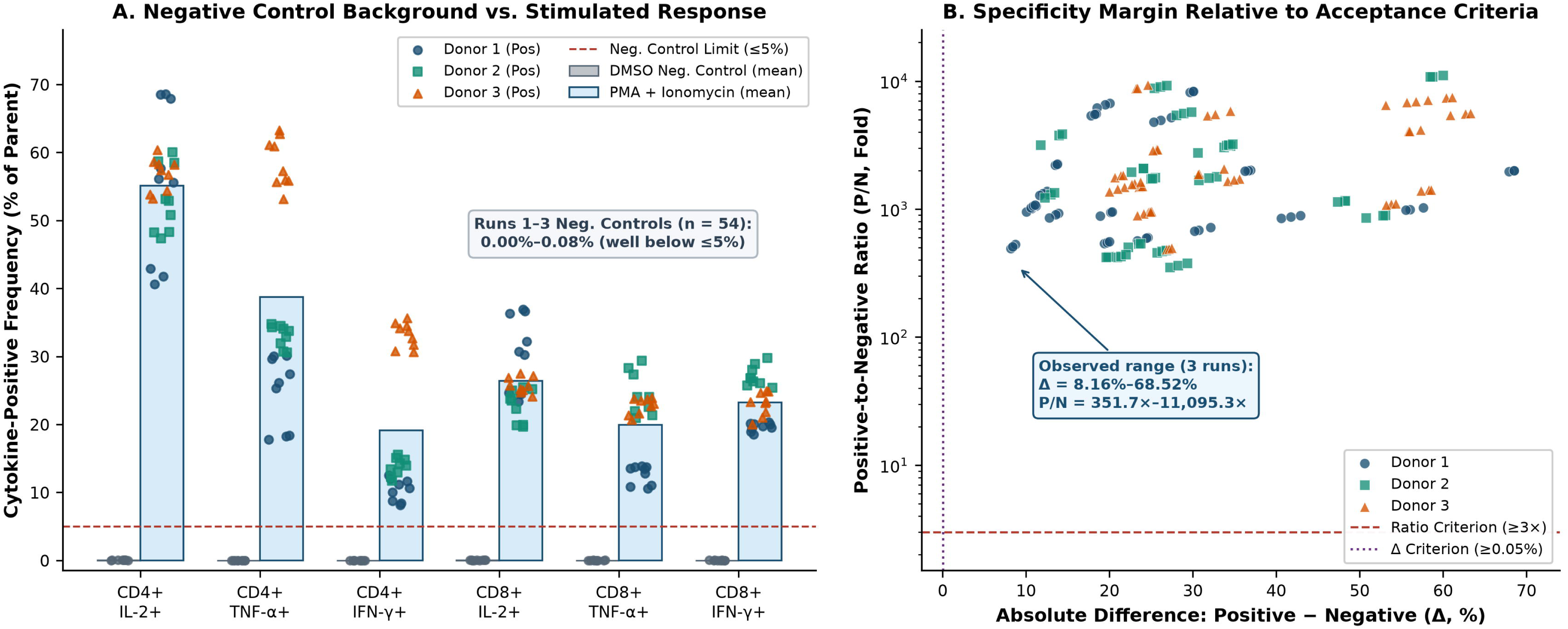
Assay system suitability and specificity across three healthy donors and three independent analytical runs. **(A)** Comparison of unstimulated negative-control (DMSO, gray bars/points; Runs 1–3, n = 54) and PMA+Ionomycin-stimulated (blue bars; colored markers by donor) intracellular cytokine frequencies (% of parent CD4+ or CD8+ T cells) across all six cytokine readouts. Negative-control frequencies across Runs 1–3 (n = 54), as well as including the 25 h stability time point (n = 72 total), all remained between 0.00% and 0.08%, well below the ≤5% system suitability limit (red dashed line). **(B)** Specificity margin plotted as positive-to-negative ratio (P/N, log scale) versus absolute percentage-point difference (Δ = Positive − Negative) for all computable determinations across Runs 1–3, showing observed ranges of Δ = 8.16–68.52% and P/N = 351.7–11,095.3-fold relative to prespecified acceptance thresholds (P/N ≥3×, red dashed line; Δ ≥0.05%, purple dotted line).

**Table 2.** Assay system suitability (negative control background) and specificity (PMA+Ionomycin vs. DMSO) across three healthy donors and three analytical runs.

| **Cytokine Readout (% of Parent)** | **Neg. Control Range, DMSO (%)** | **Pos. Control Range, PMA+Ionomycin (%)** | **Absolute Difference Δ Range (%)** | **Computable P/N Ratio Range (Fold)** | **Qualification Outcome** |
|---|---|---|---|---|---|
| CD4+IL-2+ / CD4+ T | 0.00–0.05 | 40.61–68.54 | 40.57–68.52 | 946.40–6,854.00 | Pass (≥3×; Δ ≥0.05%) |
| CD4+TNF-α+ / CD4+ T | 0.00–0.06 | 17.77–63.27 | 17.77–63.26 | 444.25–6,327.00 | Pass (≥3×; Δ ≥0.05%) |
| CD4+IFN-γ+ / CD4+ T | 0.00–0.02 | 8.17–35.62 | 8.16–35.60 | 510.00–3,561.00 | Pass (≥3×; Δ ≥0.05%) |
| CD8+IL-2+ / CD8+ T | 0.00–0.08 | 19.63–36.94 | 19.60–36.90 | 351.71–3,694.00 | Pass (≥3×; Δ ≥0.05%) |
| CD8+TNF-α+ / CD8+ T | 0.00–0.07 | 10.58–29.36 | 10.57–29.31 | 358.86–2,854.00 | Pass (≥3×; Δ ≥0.05%) |
| CD8+IFN-γ+ / CD8+ T | 0.00–0.06 | 18.54–29.79 | 18.52–29.79 | 435.50–11,095.34 | Pass (≥3×; Δ ≥0.05%) |

*Note: Negative-control ranges include Runs 1–3 (n = 54) and the 25 h stability time point (n = 72 total); positive-control, Δ, and P/N ranges summarize Runs 1–3 (n = 27 stimulated determinations per cytokine). Fourteen individual P/N entries were NA due to 0.00% negative-control frequency and passed via Δ. Full datasets are provided in Supplementary Tables S2–S4.*

Following 12 h PMA+Ionomycin stimulation, strong cytokine responses were detected across all three donors and all three runs (Figure 3A; Table 2). Absolute differences (Δ) ranged from 8.16% to 68.52%, exceeding the ≥0.05% acceptance threshold by >160-fold across every determination (Supplementary Table S4). Across CD4+ T cells, Δ spanned 40.57–68.52% for IL-2, 17.77–63.26% for TNF-α, and 8.16–35.60% for IFN-γ; across CD8+ T cells, Δ spanned 19.60–36.90% for IL-2, 10.57–29.31% for TNF-α, and 18.52–29.79% for IFN-γ (with comparable Δ values of 9.79–56.40% at 25 h). Among all computable P/N ratios (excluding 14 determinations with 0.00% negative control denoted NA), P/N ratios ranged from 351.71-fold to 11,095.34-fold, surpassing the ≥3-fold threshold by more than two orders of magnitude (Figure 3B; Supplementary Table S3). Thus, specificity passed completely across all six cytokine readouts, all donors, and all runs.

### 3.2 Intra-assay and inter-assay precision across five analytical modules

Across the 71 total cellular readouts spanning Modules A–E, 40 protocol-designated primary evaluated readouts (typically >5% of parent) underwent formal precision qualification, while 31 low-abundance combinatorial subsets (≤5% of parent: 24 in Module C and 7 in Module D) were cataloged separately for completeness (Figure 4; Table 3; Supplementary Tables S1 and S5–S13).

**Figure 4.**
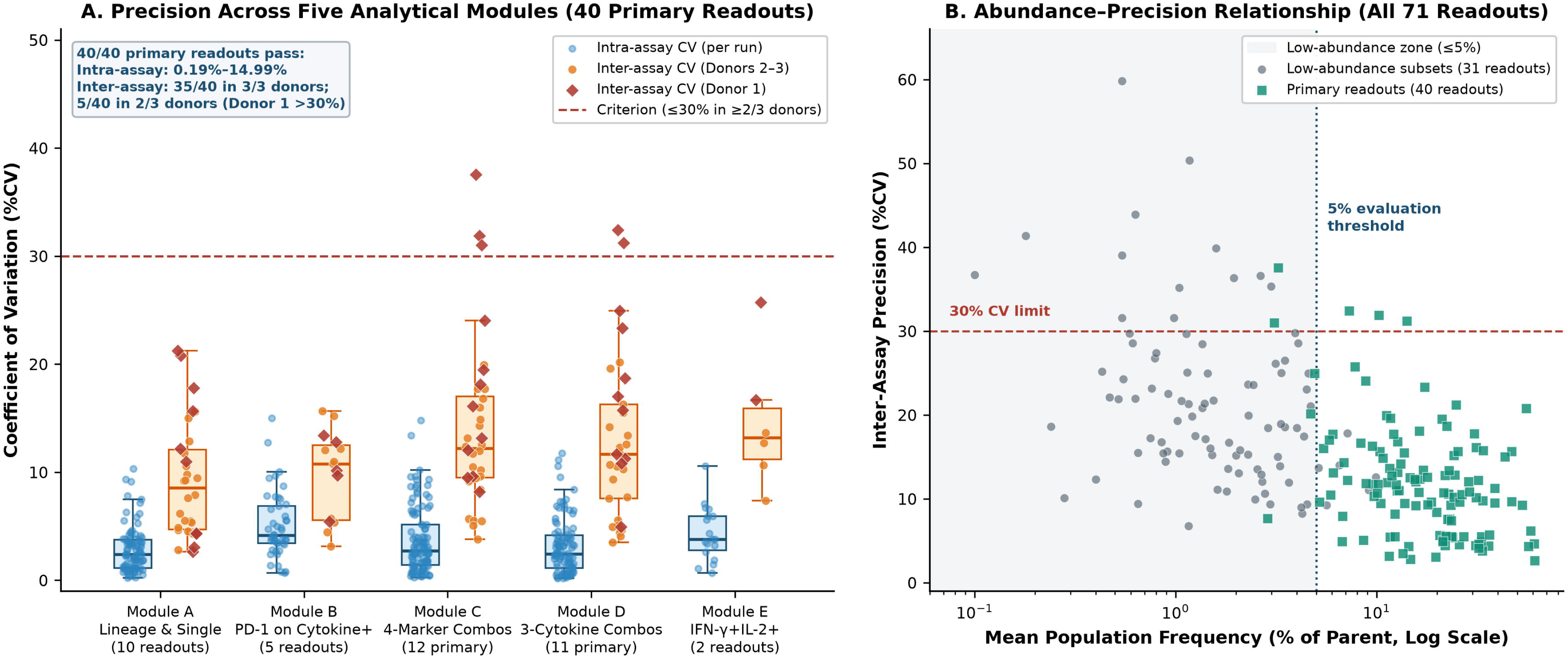
Intra-assay precision, inter-assay precision, and abundance–imprecision relationship across all 71 cellular readouts. **(A)** Distribution of intra-assay %CV (blue boxplots/points; n = 3 replicates/run across 9 donor-run evaluations) and inter-assay %CV (orange boxplots; Donors 2–3 in amber circles, Donor 1 in crimson diamonds) across Modules A–E for the 40 protocol-designated primary evaluated readouts (typically >5% of parent). All 40 primary readouts met prespecified qualification criteria (intra-assay CV 0.19–14.99%; inter-assay CV ≤30% in 3/3 donors for 35/40 readouts and in 2/3 donors for 5/40 combinatorial readouts in Modules C and D). **(B)** Inter-assay %CV plotted against mean population abundance (% of parent, log scale) across all 213 donor-readout pairs (71 readouts × 3 donors; 40 primary evaluated readouts in teal squares and 31 low-abundance ≤5% subsets in slate circles), illustrating increased inter-run dispersion below the 5% evaluation threshold (vertical dotted line; gray shaded zone).

**Table 3.** Summary of intra-assay precision, inter-assay precision, and 25 h post-staining stability across all 40 protocol-designated primary evaluated readouts (Modules A–E).

| **Module & Readout (% of Parent)** | **Donor Mean Range (%)** | **Intra-Assay CV (%) (n=3 replicates/run; 9 donor-run evaluations)** | **Inter-Assay CV (%) (Passing Donors)** | **Inter-Assay Donors ≤30%** | **25 h Stability CV (%) (All 3 Donors)** |
|---|---|---|---|---|---|
| **Module A: T-Cell Lineage & Single Markers** |  |  |  |  |  |
| CD4+ T / CD3+ T | 46.88–61.21 | 0.22–6.16 | 2.65–15.63 | 3/3 | 1.81–2.71 |
| CD8+ T / CD3+ T | 33.67–43.56 | 0.38–4.60 | 4.39–15.02 | 3/3 | 1.03–2.57 |
| CD4+IL-2+ / CD4+ T | 53.10–56.78 | 0.53–3.16 | 4.32–20.80 | 3/3 | 1.81–2.58 |
| CD4+PD-1+ / CD4+ T | 14.39–23.41 | 0.89–7.50 | 2.81–9.26 | 3/3 | 3.10–5.47 |
| CD4+TNF-α+ / CD4+ T | 24.79–58.43 | 0.75–7.17 | 4.88–21.23 | 3/3 | 1.12–4.90 |
| CD4+IFN-γ+ / CD4+ T | 10.37–33.21 | 2.05–10.34 | 5.49–15.66 | 3/3 | 4.90–9.43 |
| CD8+IL-2+ / CD8+ T | 22.74–30.61 | 0.77–3.45 | 4.54–17.78 | 3/3 | 3.93–6.85 |
| CD8+PD-1+ / CD8+ T | 6.76–9.57 | 1.36–9.33 | 7.91–12.19 | 3/3 | 6.04–7.81 |
| CD8+TNF-α+ / CD8+ T | 12.63–24.45 | 0.84–4.14 | 5.34–12.85 | 3/3 | 0.80–9.61 |
| CD8+IFN-γ+ / CD8+ T | 19.63–27.10 | 1.54–4.39 | 3.05–7.62 | 3/3 | 3.11–9.86 |
| **Module B: PD-1 on CD3+ and Cytokine+ T Cells** |  |  |  |  |  |
| CD3+PD-1+ / CD3+ T | 11.53–16.23 | 0.79–7.84 | 3.15–10.78 | 3/3 | 3.80–5.60 |
| CD4+TNF-α+PD-1+ / CD4+TNF-α+ | 23.90–31.31 | 0.78–5.51 | 4.46–10.17 | 3/3 | 3.07–5.36 |
| CD4+IFN-γ+PD-1+ / CD4+IFN-γ+ | 32.04–47.00 | 0.67–9.66 | 5.72–12.19 | 3/3 | 2.87–12.24 |
| CD8+TNF-α+PD-1+ / CD8+TNF-α+ | 12.89–24.23 | 3.42–14.99 | 10.98–15.19 | 3/3 | 7.35–15.12 |
| CD8+IFN-γ+PD-1+ / CD8+IFN-γ+ | 15.66–25.34 | 3.66–12.73 | 12.05–15.66 | 3/3 | 3.64–12.30 |
| **Module C: 4-Marker Combinations & Polyfunctionality** |  |  |  |  |  |
| CD4+IL-2+TNF-α+IFN-γ+PD-1− / CD4+ T | 3.24–12.72 | 0.69–14.81 | 16.01–16.80* | 2/3* | 3.63–12.56 |
| CD4+IL-2+TNF-α+IFN-γ−PD-1− / CD4+ T | 10.24–15.62 | 0.27–9.29 | 9.19–13.15* | 2/3* | 3.82–12.84 |
| CD4+IL-2+TNF-α−IFN-γ−PD-1− / CD4+ T | 12.13–31.18 | 0.38–13.42 | 10.22–17.73 | 3/3 | 2.80–4.49 |
| CD8+IL-2+TNF-α+IFN-γ+PD-1− / CD8+ T | 3.09–6.86 | 1.77–8.01 | 14.31–17.72* | 2/3* | 2.19–9.21 |
| CD8+IL-2+TNF-α−IFN-γ−PD-1− / CD8+ T | 11.17–21.16 | 0.35–3.83 | 12.55–19.95 | 3/3 | 2.55–4.01 |
| CD8+IL-2−TNF-α+IFN-γ+PD-1− / CD8+ T | 5.20–10.75 | 1.10–8.79 | 9.63–14.87 | 3/3 | 7.58–15.83 |
| Single-positive (CD4+, 4-marker) | 20.55–38.69 | 0.38–8.60 | 3.78–9.52 | 3/3 | 1.94–2.28 |
| Double-positive (CD4+, 4-marker) | 16.26–25.90 | 0.95–6.69 | 8.40–18.11 | 3/3 | 3.91–5.99 |
| Triple-positive (CD4+, 4-marker) | 8.81–23.66 | 0.85–10.20 | 5.52–24.05 | 3/3 | 1.36–7.49 |
| Single-positive (CD8+, 4-marker) | 18.66–28.58 | 0.60–3.37 | 5.05–12.06 | 3/3 | 1.91–2.44 |
| Double-positive (CD8+, 4-marker) | 12.33–16.38 | 1.38–4.73 | 5.49–12.36 | 3/3 | 2.35–8.74 |
| Triple-positive (CD8+, 4-marker) | 6.09–10.46 | 0.43–3.94 | 9.46–13.14 | 3/3 | 3.11–5.13 |
| **Module D: 3-Cytokine Combinations & Polyfunctionality** |  |  |  |  |  |
| CD4+IL-2+TNF-α+IFN-γ+ / CD4+ T | 7.31–22.61 | 1.58–8.39 | 7.57–10.30* | 2/3* | 1.64–8.80 |
| CD4+IL-2+TNF-α+IFN-γ− / CD4+ T | 14.17–22.14 | 1.17–9.54 | 5.56–13.42* | 2/3* | 3.92–9.50 |
| CD4+IL-2+TNF-α−IFN-γ− / CD4+ T | 13.74–33.88 | 0.19–11.76 | 10.51–15.75 | 3/3 | 2.88–4.18 |
| CD8+IL-2+TNF-α+IFN-γ+ / CD8+ T | 4.92–9.53 | 0.19–6.86 | 11.86–24.94 | 3/3 | 4.31–9.35 |
| CD8+IL-2+TNF-α−IFN-γ− / CD8+ T | 11.72–22.32 | 0.27–3.50 | 12.30–19.60 | 3/3 | 2.52–3.29 |
| CD8+IL-2−TNF-α−IFN-γ+ / CD8+ T | 2.87–5.81 | 0.49–11.16 | 7.69–20.16 | 3/3 | 0.65–17.03 |
| CD8+IL-2−TNF-α+IFN-γ+ / CD8+ T | 6.72–13.18 | 1.33–6.72 | 4.93–14.18 | 3/3 | 9.85–14.69 |
| Single-positive (CD4+, 3-cytokine) | 21.87–38.70 | 0.28–7.30 | 4.42–11.28 | 3/3 | 1.72–2.42 |
| Double-positive (CD4+, 3-cytokine) | 17.35–32.16 | 0.66–7.48 | 4.10–23.32 | 3/3 | 3.42–6.76 |
| Single-positive (CD8+, 3-cytokine) | 17.96–28.88 | 0.43–3.51 | 4.93–10.82 | 3/3 | 1.45–2.43 |
| Double-positive (CD8+, 3-cytokine) | 12.49–17.89 | 0.34–3.93 | 3.51–12.59 | 3/3 | 2.32–7.05 |
| **Module E: IL-2 / IFN-γ Co-Expression** |  |  |  |  |  |
| CD4+IFN-γ+IL-2+ / CD4+ T | 7.81–23.49 | 1.88–10.58 | 7.38–25.74 | 3/3 | 3.77–8.18 |
| CD8+IFN-γ+IL-2+ / CD8+ T | 8.32–11.87 | 0.67–6.71 | 12.72–16.68 | 3/3 | 3.42–11.77 |

*\*Met the prespecified ≥2/3 donor acceptance criterion (Donors 2 and 3 ≤30%); Donor 1 inter-assay CVs for these five readouts were 37.54% (mean 3.24%, <5%), 31.87%, 31.00% (mean 3.09%, <5%), 32.41%, and 31.23%, respectively, driven by lower Donor 1 stimulation response in Run 3. Among the 40 protocol-designated primary evaluated readouts (typically >5% of parent), four combinatorial subsets had individual donor means ≤5% (CD4+IL-2+TNF-α+IFN-γ+PD-1−, Donor 1: 3.24%; CD8+IL-2+TNF-α+IFN-γ+PD-1−, Donor 1: 3.09%; CD8+IL-2+TNF-α+IFN-γ+, Donor 1: 4.92%; and CD8+IL-2−TNF-α−IFN-γ+, Donors 2 and 3: 4.70% and 2.87%, Donor 1: 5.81%) and were retained in the evaluated set per the qualification report. All 31 additional low-abundance (≤5%) subsets are summarized in Supplementary Table S1 and detailed in Supplementary Tables S5–S22.*

Primary evaluated readouts (40 populations). Within-run repeatability was tight across all five modules, with intra-assay %CV ranging from 0.19% to 14.99% across all 360 donor-run evaluations (100% below 15%, less than half the ≤30% limit; Figure 4A; Table 3). Module-level precision performance was as follows:

- Module A (10/10 primary readouts): CD4+/CD3+ and CD8+/CD3+ lineage ratios achieved intra-assay CVs of 0.22–6.16% and inter-assay CVs of 2.65–15.63%. Single-marker PD-1+, IL-2+, TNF-α+, and IFN-γ+ readouts yielded intra-assay CVs of 0.53–10.34% and inter-assay CVs of 2.81–21.23%. All 10 readouts passed in 3/3 donors.
- Module B (5/5 primary readouts): CD3+PD-1+ and PD-1+ frequencies within effector CD4+ and CD8+ TNF-α+ or IFN-γ+ T cells demonstrated intra-assay CVs of 0.67–14.99% and inter-assay CVs of 3.15–15.66%. All 5 readouts passed in 3/3 donors.
- Module C (12 primary readouts): Intra-assay CVs ranged from 0.27% to 14.81%. Nine of 12 readouts passed inter-assay CV ≤30% in 3/3 donors (3.78–24.05%), including all six aggregate single-, double-, and triple-positive polyfunctional summaries (3.78–24.05%). Three PD-1− combinatorial subsets (CD4+IL-2+TNF-α+IFN-γ+PD-1−, CD4+IL-2+TNF-α+IFN-γ−PD-1−, and CD8+IL-2+TNF-α+IFN-γ+PD-1−) passed in 2/3 donors (Donors 2 and 3: 9.19–17.72%), whereas Donor 1 yielded inter-assay CVs of 37.54%, 31.87%, and 31.00% (notably, Donor 1 means for the first and third subsets were themselves <5%: 3.24% and 3.09%).
- Module D (11 primary readouts): Intra-assay CVs ranged from 0.19% to 11.76%. Nine of 11 readouts passed inter-assay CV ≤30% in 3/3 donors (3.51–24.94%), including all four aggregate single- and double-positive summaries (3.51–23.32%). Two CD4+ subsets (CD4+IL-2+TNF-α+IFN-γ+ and CD4+IL-2+TNF-α+IFN-γ−) passed in 2/3 donors (Donors 2 and 3: 5.56–13.42%), whereas Donor 1 yielded inter-assay CVs of 32.41% and 31.23%. Inspection of Run 3 raw data confirmed that Donor 1 showed reduced overall IL-2/TNF-α stimulation amplitude in Run 3 despite tight within-run precision (Run 3 intra-assay CVs 0.86–3.40%).
- Module E (2/2 primary readouts): Canonical CD4+IFN-γ+IL-2+ and CD8+IFN-γ+IL-2+ populations achieved intra-assay CVs of 0.67–10.58% and inter-assay CVs of 7.38–25.74%, passing in 3/3 donors.

Overall, 100% (40/40) of protocol-designated primary evaluated readouts satisfied prespecified precision criteria (intra- and inter-assay CV ≤30% in ≥2/3 donors), with 35/40 passing in 3/3 donors and 5/40 passing in 2/3 donors.

Low-abundance combinatorial subsets (31 subsets ≤5% of parent). Although exempt from formal acceptance criteria, all 31 low-abundance subsets were evaluated to define the empirical abundance–imprecision relationship (Figure 4B; Supplementary Table S1). Notably, 100% (31/31) achieved intra-assay CV ≤30% (0.61–26.83%) and 27/31 (87.1%) met inter-assay CV ≤30% in ≥2/3 donors. Only four ultra-low-frequency subsets (typical donor means 0.10–1.17% of parent, e.g., CD4+IL-2−TNF-α−IFN-γ+PD-1− [inter-assay CV up to 59.85%] and CD8+IL-2−TNF-α+IFN-γ−PD-1+ [35.18–41.36%]) exceeded 30% inter-assay CV in ≥2 donors, empirically supporting the 5% abundance evaluation boundary.

### 3.3 Post-staining 25 h stability at 2–8 °C

To establish an actionable post-staining acquisition window for batched clinical trial workflows, stained PBMC plates from Run 1 were stored at 2–8 °C protected from light and acquired again 25 h after initial C0 measurement (Figure 5; Table 4; Supplementary Tables S14–S22).

**Figure 5.**
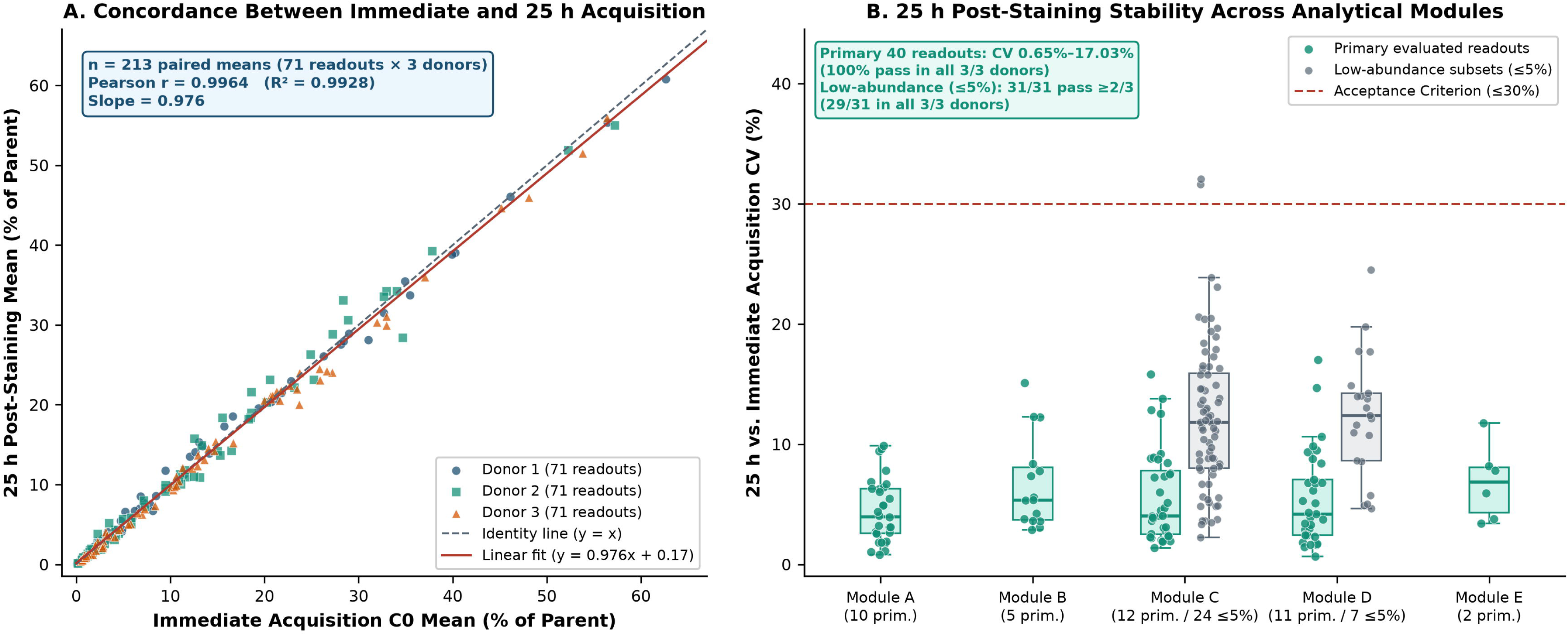
Twenty-five-hour post-staining stability (2–8 °C, protected from light) relative to immediate acquisition (C0). **(A)** Concordance scatter plot of paired immediate (C0) versus 25 h post-staining mean frequencies across all 71 cellular readouts and three healthy donors (n = 213 paired means), showing near-unity agreement (Pearson r = 0.9964, R^2^ = 0.9928, linear regression y = 0.976x + 0.17 [crimson solid line] versus identity line y = x [slate dashed line]). **(B)** Stability %CV distribution across Modules A–E for the 40 primary evaluated readouts (teal, range 0.65–17.03%, 100% pass in 3/3 donors) and 31 low-abundance (≤5%) subsets (slate, 29/31 pass in 3/3 donors and 31/31 pass in ≥2/3 donors) relative to the ≤30% acceptance criterion (red dashed line).

**Table 4.** Representative paired immediate (C0) versus 25 h post-staining (2–8 °C, dark) mean frequencies and stability %CV across Modules A, B, and E (three healthy donors).

| **Module & Readout (% of Parent)** | **Donor 1 C0 → 25 h (CV%)** | **Donor 2 C0 → 25 h\* (CV%)** | **Donor 3 C0 → 25 h (CV%)** | **Stability Outcome** |
|---|---|---|---|---|
| CD4+ T / CD3+ T | 62.64 → 60.78 (1.81%) | 57.20 → 55.03 (2.64%) | 48.10 → 45.97 (2.71%) | Pass (3/3) |
| CD8+ T / CD3+ T | 34.94 → 35.46 (1.03%) | 37.79 → 39.30 (2.57%) | 45.18 → 44.67 (1.77%) | Pass (3/3) |
| CD4+IL-2+ / CD4+ T | 56.45 → 55.37 (1.89%) | 52.27 → 51.90 (1.81%) | 53.81 → 51.51 (2.58%) | Pass (3/3) |
| CD4+PD-1+ / CD4+ T | 14.13 → 13.93 (5.47%) | 15.02 → 14.22 (3.10%) | 23.43 → 21.93 (4.03%) | Pass (3/3) |
| CD4+TNF-α+ / CD4+ T | 26.30 → 26.10 (3.21%) | 32.94 → 34.23 (4.90%) | 56.39 → 55.92 (1.12%) | Pass (3/3) |
| CD4+IFN-γ+ / CD4+ T | 10.62 → 10.32 (4.90%) | 13.33 → 14.94 (9.43%) | 32.98 → 29.92 (6.26%) | Pass (3/3) |
| CD8+IL-2+ / CD8+ T | 31.05 → 28.14 (6.40%) | 23.19 → 22.19 (3.93%) | 27.19 → 24.03 (6.85%) | Pass (3/3) |
| CD8+PD-1+ / CD8+ T | 6.75 → 7.02 (6.32%) | 7.28 → 7.21 (7.81%) | 10.30 → 9.31 (6.04%) | Pass (3/3) |
| CD8+TNF-α+ / CD8+ T | 13.41 → 14.81 (6.66%) | 28.34 → 33.10 (9.61%) | 23.76 → 23.99 (0.80%) | Pass (3/3) |
| CD8+IFN-γ+ / CD8+ T | 19.36 → 19.58 (3.11%) | 28.90 → 30.60 (4.40%) | 23.70 → 20.04 (9.86%) | Pass (3/3) |
| CD3+PD-1+ / CD3+ T | 11.45 → 11.26 (5.60%) | 11.67 → 10.97 (3.80%) | 16.70 → 15.22 (5.34%) | Pass (3/3) |
| CD4+TNF-α+PD-1+ / CD4+TNF-α+ | 28.96 → 28.93 (3.07%) | 25.22 → 23.16 (5.36%) | 31.93 → 30.33 (4.25%) | Pass (3/3) |
| CD4+IFN-γ+PD-1+ / CD4+IFN-γ+ | 46.11 → 46.06 (2.87%) | 34.67 → 28.39 (12.24%) | 37.03 → 36.01 (3.61%) | Pass (3/3) |
| CD8+TNF-α+PD-1+ / CD8+TNF-α+ | 21.25 → 20.73 (7.35%) | 13.12 → 10.89 (15.12%) | 25.92 → 23.06 (7.76%) | Pass (3/3) |
| CD8+IFN-γ+PD-1+ / CD8+IFN-γ+ | 22.84 → 22.99 (3.64%) | 16.48 → 14.28 (12.30%) | 26.61 → 24.24 (8.37%) | Pass (3/3) |
| CD4+IFN-γ+IL-2+ / CD4+ T | 7.84 → 7.51 (5.92%) | 9.49 → 9.15 (8.18%) | 21.76 → 21.76 (3.77%) | Pass (3/3) |
| CD8+IFN-γ+IL-2+ / CD8+ T | 8.12 → 6.73 (11.77%) | 12.49 → 11.05 (7.80%) | 12.87 → 12.35 (3.42%) | Pass (3/3) |

*\*Donor 2 stability CV% was calculated across three C0 replicates and two acquired 25 h replicates (n = 5); Donors 1 and 3 included three C0 and three 25 h replicates (n = 6). Full replicate-level stability datasets for Modules A–E (all 71 readouts) are provided in Supplementary Tables S14–S22.*

Across all 40 primary evaluated readouts, combined C0–25 h %CV ranged from 0.65% to 17.03%, with 100% (3/3 donors) passing the ≤30% criterion on every readout (Table 3; Figure 5B). Module-level stability %CV ranges were 1.03–2.71% for CD4+/CD8+ lineage ratios, 0.80–9.86% for single-marker PD-1 and cytokines (Module A), 2.87–15.12% for PD-1 on effector cytokine-positive cells (Module B), 1.36–15.83% for primary four-marker subsets and summaries (Module C), 0.65–17.03% for primary three-cytokine subsets and summaries (Module D), and 3.42–11.77% for dual IFN-γ+IL-2+ subsets (Module E).

Across all 213 paired donor means encompassing both primary and low-abundance readouts (71 readouts × 3 donors), 25 h frequencies showed near-unity linear concordance with immediate C0 acquisition (Pearson r = 0.9964, R^2^ = 0.9928, slope = 0.976, intercept = +0.17%; Figure 5A). Among the 31 low-abundance (≤5%) subsets, 29/31 met ≤30% CV in all 3/3 donors and 31/31 (100%) met ≤30% in ≥2/3 donors; only two ultra-low single-donor measurements slightly exceeded 30% (CD4+IL-2−TNF-α+IFN-γ+PD-1− in Donor 2: CV 31.60%, C0 mean 2.25%; CD8+IL-2−TNF-α+IFN-γ−PD-1+ in Donor 1: CV 32.06%, C0 mean 0.08%). Negative-control cytokine backgrounds remained 0.00–0.07% at 25 h (Supplementary Table S2). Collectively, these results confirm that stained PBMC samples remain analytically stable for at least 25 h at 2–8 °C protected from light.

## 4. Discussion

### 4.1 Clinical cytometry significance and comparison with ICS qualification benchmarks

In this study, we completed a fit-for-purpose, GLP-aligned qualification of an eight-color clinical flow cytometry assay simultaneously quantifying PD-1 (CD279) and intracellular effector cytokines (IL-2, IFN-γ, TNF-α) in cryopreserved human PBMC. Our findings revealed three key analytical strengths: (i) negligible unstimulated background (0.00–0.08%) paired with robust stimulated signal margins (Δ 8.16–68.52%; P/N ≥351.7-fold); (ii) tight intra-assay repeatability (0.19–14.99%) and acceptable multi-analyst, multi-run inter-assay precision across all 40 protocol-designated primary evaluated readouts spanning lineage, checkpoint co-expression, and polyfunctional cytokine combinations; and (iii) verified 25 h post-staining stability at 2–8 °C protected from light (primary CV 0.65–17.03%; r = 0.9964).

These performance characteristics compare favorably with published ICS standardization and qualification studies. Maecker et al. reported inter-laboratory CVs of 17–44% in multicenter cytokine flow cytometry standardization [17], Horton et al. established an eight-color human ICS framework with typical intra-assay CVs below 20–30% for well-represented subsets [8], Donaldson et al. reported total variability of ∼20–40% in an eight-color non-human primate ICS qualification [18], and the FLUCOP consortium observed pooled intra-assay and inter-assay geometric CVs of 23% and 28%, respectively, for polypositive influenza-specific CD4+ T cells [9]. Consistent with CLSI H62 and Selliah et al. [11,12], applying a ≤30% CV acceptance threshold under a ≥2/3 donor population rule balanced analytical rigor with realistic biological variability in functional PBMC cytometry.

### 4.2 Panel design, dual-stage PD-1 staining, and the 5% abundance boundary

Co-measuring PD-1 alongside intracellular IL-2, IFN-γ, and TNF-α in a single panel addresses an important pharmacodynamic need in checkpoint-blockade and cancer vaccine clinical trials [2,7]. Three technical design features contributed to the clarity of population separation observed in Figure 2 and Supplementary Figure S1. First, incorporating FVS780 viability exclusion and Human TruStain FcX™ blockade minimized dead-cell and Fc-mediated background—critical because omitting viability discrimination can inflate apparent cytokine-positive T-cell frequencies by up to twofold [8]. Second, dual-stage staining of PD-1 (BV421, clone MIH4)—combining pre-fixation surface incubation (2.5 μL) with inclusion in the post-permeabilization cocktail (2.5 μL within the 32.5 μL premix)—simultaneously preserves native surface PD-1 recognition before formaldehyde cross-linking and captures any intracellular or internalized PD-1 pool resulting from 12 h PMA+Ionomycin activation, yielding highly reproducible PD-1+ readouts across Module A (inter-assay CV 2.81–12.19%) and Module B (3.15–15.66%). Third, staining CD3, CD4, and CD8 post-permeabilization reliably preserved CD4+ lineage recovery despite PMA-induced surface CD4 downregulation [8,10].

Furthermore, evaluating all 71 readouts across Modules A–E empirically mapped how population abundance governs inter-assay imprecision (Figure 4B). Whereas all 40 primary evaluated readouts satisfied prespecified precision criteria, four of the 31 low-abundance (≤5%) four-marker subsets exceeded 30% inter-assay CV in ≥2 donors due to Poisson counting variance and minor inter-run quadrant boundary sensitivity near 0.1–1% of parent [10,11]. Importantly, aggregating sequential quadrant slices into composite polyfunctional classes (single-, double-, and triple-positive summary metrics in Modules C and D) reduced inter-assay CVs to 3.51–24.05% across all 3/3 donors, reinforcing FLUCOP’s recommendation that composite polypositive endpoints deliver higher reproducibility than isolated low-frequency combinatorial subsets [9].

### 4.3 Sources of inter-run variability and operational value of 25 h post-staining stability

Transparent reporting of borderline inter-run behavior is vital in regulated clinical cytometry. Among the 40 primary evaluated readouts, 35/40 passed inter-assay CV ≤30% in 3/3 donors, whereas 5/40 combinatorial readouts in Modules C and D passed in 2/3 donors with Donor 1 yielding inter-assay CVs of 31.00–37.54%. Replicate-level inspection confirmed that Donor 1 maintained tight within-run precision in every batch (e.g., Run 3 intra-assay CVs 0.86–3.40%), but displayed reduced overall CD4+ IL-2/TNF-α responsiveness in Run 3 relative to Runs 1 and 2. Such donor-specific inter-run shifts are well recognized in thawed PBMC functional assays and may reflect subtle vial-to-vial cryopreservation heterogeneity, thawing kinetics, or inter-analyst handling across days [10,17]. Routine clinical deployment therefore benefits from strict standardization of thawing/resting timing, inclusion of a longitudinal batch-control PBMC lot, and centralized gating review [10,17].

On the other hand, verifying 25 h post-staining stability at 2–8 °C protected from light provides direct operational value for clinical cytometry laboratories. Multi-plate ICS runs requiring 12 h stimulation plus multi-step staining frequently conclude late in the workday, or instrument queues necessitate overnight holding before acquisition. Our data confirm that fixed, stained PBMC stored at 2–8 °C in the dark for 25 h preserve lineage ratios, PD-1 expression, and multi-cytokine profiles with near-unity concordance (r = 0.9964, slope = 0.976; primary CV 0.65–17.03%). Together with our group’s pre-analytical whole-blood/PBMC stability validation on the ELISpot platform [19] and 24 h post-staining stability in IVS-sensitized ICS workflows [20], these findings establish end-to-end sample-handling windows across complementary cellular immunomonitoring assays.

### 4.4 Limitations

It is imperative to recognize the limitations of this initial qualification package. First, qualification utilized polyclonal PMA+Ionomycin stimulation in cryopreserved PBMC from three commercial healthy donors rather than antigen-specific peptide pools (e.g., viral recall antigens or tumor neoantigens) in clinical patient cohorts. While polyclonal activation yields strong cytokine signals (8–69%) ideal for benchmarking precision and post-staining stability, antigen-specific T-cell frequencies in clinical trials often reside in the 0.05–2% range, where lower limit of quantification (LLOQ), limit of blank (LOB), and Poisson event-count thresholds require dedicated characterization [9,10]. Second, this qualification addressed system suitability, specificity, multi-analyst intra-/inter-assay precision, and 25 h post-staining stability; additional parameters such as LLOQ, linearity, assay robustness (deliberate variation of stimulation/permeabilization intervals), fluorescence-minus-one (FMO) gating-boundary stability, long-term cryopreservation stability, and inter-laboratory transferability were not assessed here and will be needed prior to deployment as a primary clinical endpoint [11,12]. Third, in the 25 h stability arm, two rather than three 25 h replicates were acquired for Donor 2 (n = 5 vs. n = 6 for Donors 1 and 3), though all 40 primary readouts passed in 3/3 donors with wide margin (max CV 17.03%). Fourth, while representative DxFLEX gating dot plots across the backbone and Modules A–C are provided in Figure 2 and Supplementary Figure S1, original FCS list-mode files remain archived under institutional GLP data-retention SOPs and are not deposited in a public repository. Accordingly, bridging qualification using antigen-specific peptide stimuli and longitudinal clinical trial PBMC cohorts warrants further investigation.

## 5. Conclusions

Overall, we completed a GLP-aligned, fit-for-purpose qualification of an eight-color clinical flow cytometry assay simultaneously measuring PD-1 and intracellular IL-2, IFN-γ, and TNF-α across five hierarchical analytical modules (71 cellular readouts) in cryopreserved human PBMC. The assay demonstrated minimal negative-control background (0.00–0.08%), robust specificity (Δ 8.16–68.52%; P/N ≥351.7-fold), high intra- and inter-assay precision across all 40 protocol-designated primary evaluated readouts (intra-assay CV 0.19–14.99%; inter-assay CV ≤30% in ≥2/3 donors), and verified 25 h post-staining stability at 2–8 °C protected from light (CV 0.65–17.03%; r = 0.9964). Complementing our previously validated GLP three-cytokine ELISpot panel [19] and IVS sensitization workflow [20], this qualified PD-1 and polyfunctional ICS workflow provides a practical, well-documented bioanalytical foundation for cellular immunomonitoring in immuno-oncology and vaccine clinical trials.

## Declarations

### Author Contributions

Jiaona Guang and Min Tang contributed equally to this work. Jiaona Guang served as project lead, directing assay qualification execution, experimental oversight, and data processing; Min Tang provided methodological guidance and technical supervision; Ming Ni and Ziwei Zhang performed the flow cytometry qualification experiments and data acquisition; Lijie Jiang was responsible for project management and coordination; Hongjuan Wang performed independent quality assurance (QA) oversight and GLP compliance auditing; Kaitong Li conceived and supervised the study, drafted the manuscript, and completed the final scientific review. All authors read and approved the final manuscript.

### Ethics Statement

Cryopreserved human PBMC from three de-identified healthy adult donors were obtained as commercial biospecimens from a commercial supplier (TPCS). Because this in vitro method qualification used exclusively commercially procured, de-identified human PBMC without prospective recruitment, clinical intervention, or access to personally identifiable donor information, no study-specific clinical ethics protocol was required.

### Data Availability Statement

All de-identified replicate-level qualification datasets (specificity, intra-/inter-assay precision, and 25 h stability across all 71 readouts) are provided in Tables 2–4 and Supplementary Tables S1–S22, and representative gating dot plots are presented in Figure 2 and Supplementary Figure S1. Original flow cytometry standard (FCS) list-mode files, CytExpert workspaces, and audited GLP records are archived at the testing facility under institutional retention SOPs and are available upon reasonable request to the corresponding author subject to ethical and contractual constraints.

### Generative AI Use Disclosure

Generative AI tools were used only for language polishing of the manuscript text. All experimental procedures, raw-data verification, statistical checks, scientific interpretation, and conclusions were performed and verified by the authors.

## Acknowledgments

The authors thank the laboratory scientists and quality assurance personnel who supported assay execution, flow cytometer maintenance, and data verification.

## Figure Legends

**Supplementary Figure S1. Complete two-tier sequential quadrant gating hierarchy for four-marker combinatorial analysis (Module C: IL-2, TNF-α, IFN-γ, PD-1).**

Representative PMA+Ionomycin-stimulated PBMC dot plots (Donor 1) for **(A)** CD4+ T cells and **(B)** CD8+ T cells showing Tier 1 partitioning on TNF-α PE-A vs. IL-2 APC-A (left) followed by Tier 2 partitioning of each resulting parent quadrant (IL-2+TNF-α+, IL-2+TNF-α−, IL-2−TNF-α+, IL-2−TNF-α−) on PD-1 PB450-A vs. IFN-γ KO525-A (right 2×2 grids) to resolve all 16 four-marker combinations per T-cell lineage.

