## Supplementary figures and images for "Fit-for-Purpose Qualification of an Eight-Color Flow Cytometry Assay for Simultaneous Quantification of PD-1 and Polyfunctional Intracellular Cytokines (IL-2, IFN-γ, TNF-α) in Human PBMC"

### Supplementary Figures S1

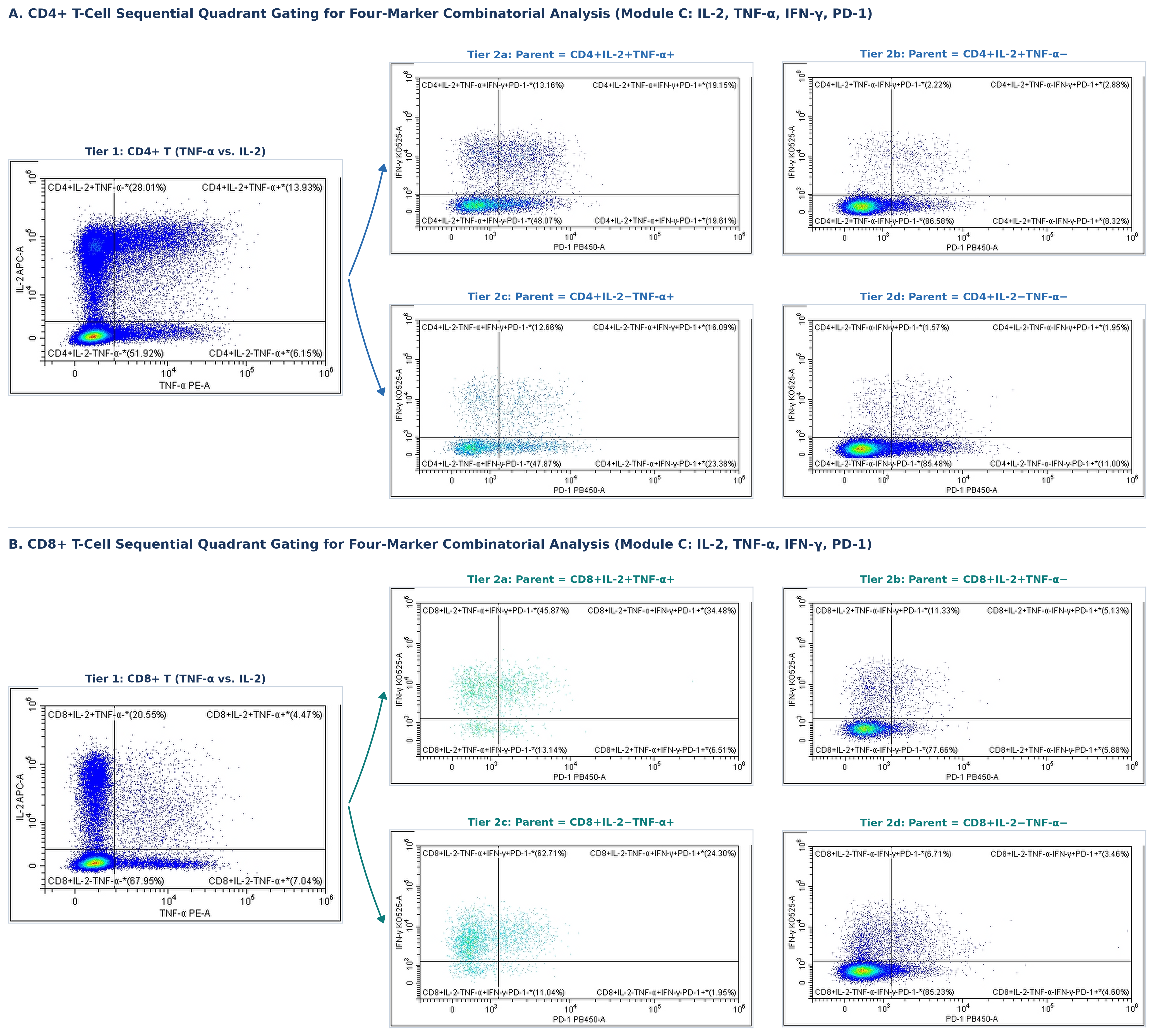
